# Non-target effects of ivermectin MDA designed for malaria on tungiasis and other skin NTDs in Kwale, Kenya: a sub-study nested within a cluster-randomised controlled trial

**DOI:** 10.64898/2026.12.21.26371101

**Authors:** Joanna Furnival-Adams, Lynne Elson, Rachel Otuko, Almudena Sanz, Eldo Elobolobo, Mercy Kariuki, Vegovito Vegove, Shadrack Mramba, Aurelia Brazeal, Mwanajuma Ngama, Allan Matano, Starford Mitora, Lydia Kasiwa, Paula Ruiz-Castillo, N Regina Rabinovich, Joseph Mwangangi, Marta Maia, Carlos Chaccour

## Abstract

**Background:** Ectoparasitic skin diseases are common amongst people living in tropical regions and in poverty and commonly cause pain and discomfort. Within a cluster-randomised controlled trial (BOHEMIA), which primarily aimed to assess the effect of ivermectin mass drug administration (MDA) against malaria, we explored the effect of ivermectin MDA on tungiasis, scabies and head lice.

**Methods:** An open-label, assessor-blind, cluster-randomised controlled trial took place in Kwale, Kenya. Clusters were randomised 1:1 to receive either a single dose of 400 mcg/kg ivermectin once a month for three months or a single dose of 400 mg albendazole with the same frequency. Cross-sectional surveys took place at 1, 2, and 3 months after the first MDA round. The primary outcome was ectoparasitic disease prevalence at 3 months, which was assessed through questionnaires and skin examinations of participants over 5 years of age. A secondary outcome was ectoparasitic disease prevalence at 1 and 2 months. Binomial logistic regression models with generalized estimating equations were used to estimate odds ratios. In an exploratory, post-hoc analysis, associations between tungiasis and sociodemographic and environmental variables were examined. This study was registered on ClinicalTrials.gov (NCT04966702).

**Results:** A total of 825 participants from 30 clusters were followed over three visits. The prevalence of scabies and head lice was below 4% at all timepoints. The prevalence of tungiasis was 7.4% at the first visit but fell to below 2% at 2 and 3 months. There was no statistically significant difference in ectoparasite prevalence between arms at any timepoint. Children aged 5-14 years had twice the odds of having tungiasis compared with participants aged 15-49 years (aOR 2.28 (1.31-3.97), p<0.01).

**Conclusion:** No effect of ivermectin MDA was observed on ectoparasites at any timepoint; however, estimates were imprecise due to sparse data. Children aged between 5 and 14 years were at particularly high risk of tungiasis infection compared to participants aged 15-49 years.

**Author summary:** Tungiasis, scabies, and head lice are skin conditions caused by ectoparasites. They mainly affect people living in tropical areas and in very poor conditions, often causing pain and discomfort. As part of a larger study looking at whether ivermectin could help reduce malaria, we also examined whether giving ivermectin to whole communities could reduce these skin infections in Kwale, Kenya.

In the study, communities were randomly assigned to receive either ivermectin or albendazole once a month for three months. We visited participants at three time points to check for skin parasites and ask questions about their health and living conditions. We also looked at whether certain age groups or environmental factors were linked to a higher risk of tungiasis.

Across 825 participants, tungiasis was fairly common at the first visit, affecting around 7% of people, but it dropped to just over 1% after three months in both groups. Scabies and head lice were rare throughout the study. There was no difference between the two treatments. Children aged 5–14 were much more likely to have tungiasis than adults.

## Introduction

Tungiasis, scabies and head lice are all ectoparasitic diseases affecting the skin. Tungiasis is caused by the flea, *Tunga penetrans*, and primarily affects communities living in extreme poverty in tropical and sub-tropical regions (1). Fleas burrow into the epidermal layer of skin, causing intense itchiness, and infestations which can lead to deformities and secondary infections (2). People with tungiasis often have difficulty walking, can be stigmatised, and infections may result in missed school or work (3). Scabies is caused by the mite, *Sarcoptes scabiei*, which burrows into the skin and causes pruritus, rash, and secondary bacterial infections, and it spread through close skin contact (4). Head lice (*Pediculus humanus capitus*) are ectoparasites that infest the scalp and hair, causing itching, and the condition particularly affects school-aged children (5).

Ivermectin is a broad-spectrum drug that is efficacious against many different endo- and ecto-parasites (6). It has been used widely for the treatment of ectoparasites such as scabies, head lice, and in veterinary medicine, ticks (7–9). It has also been used widely to kill filarial worms in mass drug administration (MDA) programmes in many tropical regions, which have been very successful (10). Its efficacy against tungiasis is less clear; two small-scale randomised controlled trials conducted by a research team in Brazil have assessed the use of ivermectin for the treatment of tungiasis, with mixed results. The first assessed the efficacy of topical ivermectin (0.8%, w/v lotion) compared to a placebo lotion and no treatment and was significantly more effective than both controls 7 days after treatment (11). Another study, however, assessed the effect of single dose of oral ivermectin (300µg/kg) on tungiasis compared to a placebo, and found no statistically significant difference between the two groups (12). Only a limited number of studies have evaluated the secondary effects of ivermectin MDA programmes for other diseases on ectoparasitic diseases, and none to our knowledge on tungiasis (13–15).

Given that there are currently no safe and accessible medicines available for the treatment of tungiasis in endemic settings, in this study, in addition to assessing the efficacy of ivermectin MDA on scabies and head lice, we explored its efficacy of against tungiasis (16). The most common method of tungiasis treatment is manual extraction of the flea. Whilst this can be effective when conducted by a professional in a sanitary environment, this procedure often takes place in unsanitary environments and can lead to secondary infections. Furthermore, sometimes parts of the flea body are left behind and continue to cause inflammation and secondary infections (17). NYDA (dimeticone) is the only treatment that has demonstrated high safety and efficacy in the treatment of tungiasis (18). Coconut oil combined with neem seed oil has also demonstrated some efficacy in the treatment of tungiasis (18).

Ivermectin MDA has recently been evaluated for malaria vector control in tropical regions, particularly in sub-Saharan Africa, where there may be overlap with populations at risk of tungiasis, scabies and head lice. In Kenya, the prevalence of tungiasis was approximately 1.3% in 2023, and in Kwale county, it was estimated to be 47% amongst schoolchildren (19,20). We were not able to identify recent data on scabies and head lice prevalence in Kenya. In a parallel trial that took place in Mozambique, we demonstrated that ivermectin MDA designed for malaria can significantly reduce the prevalence of scabies and head lice (21,22). Within a cluster-randomised trial assessing the effect of ivermectin MDA on malaria, we conducted a nested sub-study aiming to assess the efficacy of ivermectin at a single monthly dose of 400µg/kg MDA given to eligible participants in three consecutive months against tungiasis, head lice and scabies. The safety of the intervention was assessed and reported separately(23).

## Methods

### Study setting and design

This study was nested within an open-label, assessor-blind, two-arm cluster-randomized trial that took place in the sub-counties of Msambweni and Lungalunga in Kwale county, a coastal region in south-east Kenya, which was designed to assess the efficacy of ivermectin MDA against malaria (23). The study area was chosen based on the local malaria transmission dynamics and the low risk of *Loa loa*, and the trial took place at the beginning of the short rainy season. Recent surveys in this region have indicated that tungiasis is prevalent in the study area (19). The study protocol can be accessed in the Supplementary Materials.

### Participants

In the main BOHEMIA trial, clusters were selected following an enumeration exercise that took place between December 2022 and January 2023, and within these clusters, males and non-pregnant female participants aged above 5 were selected. Full inclusion and exclusion criteria are detailed in the protocol (24). In this sub-study, for operational reasons, ectoparasitic disease data collection took place in clusters where the economic evaluation took place, and for the purpose of economic data collection, these were stratified by socioeconomic status based on data from the demographic survey.

From the clusters that were included in the main trial, 15 clusters per arm were selected for economic evaluation and ectoparasitic disease follow-up (S1). Within the selected clusters, 40 participants were randomly selected using the sample function in R software. It was not possible to collect baseline data due to operational constraints. Participants were followed up monthly for 3 consecutive months after the first round of MDA.

### Procedures and outcomes

The intervention in each arm was:

1. Ivermectin: a single dose of 400mcg/kg once per month for three months
2. Albendazole (control): a single dose of 400 mg albendazole once a month for 3 months

All study drugs were delivered door-to-door and administration was directly observed by the responsible fieldworker (23). Participants were weighed prior to drug administration in order to estimate the appropriate dose.

The ivermectin product was 3 mg tablets donated by Edenbridge Pharmaceuticals. The albendazole product was 400 mg G-Abzole® chewable tablets purchased from Guilin Pharmaceuticals. The manufacturers had no role in the trial design, execution or analysis.

### Outcomes

The primary outcome was:

- tungiasis/scabies/head lice prevalence at three months after the first round of MDA.

Secondary outcomes were:

- Tungiasis/scabies/head lice prevalence one and two months after the first round of MDA
- Tungiasis/scabies severity

Fieldworkers were trained in the detection of scabies, tungiasis and head lice over two days (25). In the first day, there were presentations about each disease, and photo-based assessments. On the second day, fieldworkers visited a school and examined the feet and skin of children to practice identifying these diseases.

Ectoparasite prevalence surveys took place during the month following each round of MDA and they were conducted through examination of participants’ exposed skin, as described below.

#### Scabies

Scabies was diagnosed using the IACS 2020 diagnostic criteria, and categorized as either “clinical scabies”, or “suspected scabies” (26). Participants were first asked whether they had been experiencing itch and whether anyone in their household had been experiencing itch within the past 24 hours. They were then examined to assess the presence of lesions in the hands, knees, inner elbows, behind the knees, armpit.

#### Tungiasis

Feet were washed and then examined (S2). If tungiasis lesions were present, we indicated whether participants had at least one dead, live or manipulated lesion or clusters (groups of fleas where the individuals could not be counted). The total number of lesions was estimated, and the severity was then categorized as either Mild (1-10 lesions) or Severe (greater than 10 lesions), based on Elson et al (20).

#### Head lice

Participants’ scalps were inspected for 3 minutes and if live lice or nits were observed, they were recorded. Those with live lice were recorded as having head lice.

Participants considered to have scabies or tungiasis were referred to the local health facility.

### Covariates

Data were collected on sociodemographic and environmental factors: sex, age, wealth, number of household members, cluster-level population density, mean daily temperature (celsius), and mean monthly rainfall (mm) during the main BOHEMIA trial. Age categories were determined based on a previous study (27). Wealth categories were calculated according to Xie et al (28). Categories for the number of household members, and population density were determined based on the median and interquartile range. Mean day temperature and mean rainfall reflected cluster-level means at each of four visits (baseline, and 1, 2 and 3 months post-baseline). Data collected during the main trial on day temperature and rainfall allowed for baseline data on these variables. Whilst we were unable to collect baseline data for this sub-study, we were able to obtain baseline data for environmental variables from the main BOHEMIA trial.

### Statistical analysis

The sample size was calculated using the Hayes and Bennet formula, which takes into account inter-cluster variation (29). Assuming a 6% prevalence of scabies in the control group based on pilot observations, a minimum cluster size of 40 participants with 15 clusters per arm was required to detect a 60% effect size with 80% power at 5% significance and a kappa of 0.25. The sample size was calculated based on an estimated scabies prevalence and effect size because this outcome had the strongest evidence of an effect of ivermectin.

We compared the prevalence of each ectoparasite (tungiasis, scabies and head lice) in the albendazole versus the ivermectin arm in a binomial regression model and estimated the efficacy of ivermectin using a binomial regression model. To account for correlation between clusters, we used generalized estimating equations (GEE) with a logit link and an exchangeable working correlation structure. Intervention effects were expressed as odds ratios (OR) or adjusted ORs (aOR, where sex and age were included as covariates), with 95% confidence intervals and their p-value. Participants with missing outcome data were excluded from the relevant analysis.

In an exploratory, post-hoc analysis, we also assessed whether there were associations between tungiasis and specified sociodemographic, and environmental variables using binomial regression. To account for correlation among participants within clusters, we used generalized estimating equations (GEE) with a logit link and an exchangeable working correlation structure to account for clustering. We first conducted univariate analyses with each variable, and if any variable indicated a possible association with tungiasis p<0.1, it was included in the multivariate analysis.

All statistical analyses were conducted using RStudio (version 4.1.1, R Foundation for Statistical Computing, Vienna, Austria).

This study was registered on ClinicalTrials.gov (NCT04966702, https://clinicaltrials.gov/study/NCT04966702).

## Ethics approval

Ethical approval was obtained from KEMRI Scientific & Ethics Review Unit (4616), Oxford Tropical Research Ethics Committee (18–23), the Institutional Review Board of the Hospital Clinic of Barcelona (HCB/2019/113) and the World Health Organization Research Ethics Review Committee (ERC.0003574). Regulatory approval was obtained from Pharmacy and Poisons Board of Kenya (ECCT/23/02/06). Written informed consent was obtained from all the adult participants and from all the parents or guardians of the children younger than 18 years of age. Informed assent was obtained from all adolescents 13 to 17 years of age.

## Data sharing statement

Individual de-identified participant data can be accessed in the Supplementary Materials.

## Results

### Efficacy of ivermectin MDA against ectoparasitic diseases

A total of 825 participants from 30 clusters were recruited into the trial between October and December 2023, 440 in the albendazole group and 385 in the ivermectin group. The flow of participants is described in Fig 1. Sociodemographic characteristics were balanced between arms; the median age was 19.4 years in the ivermectin arm, and 18.6 years in the albendazole arm, and a similar proportion of females vs males were recruited (Table 1).

**Figure 1.**
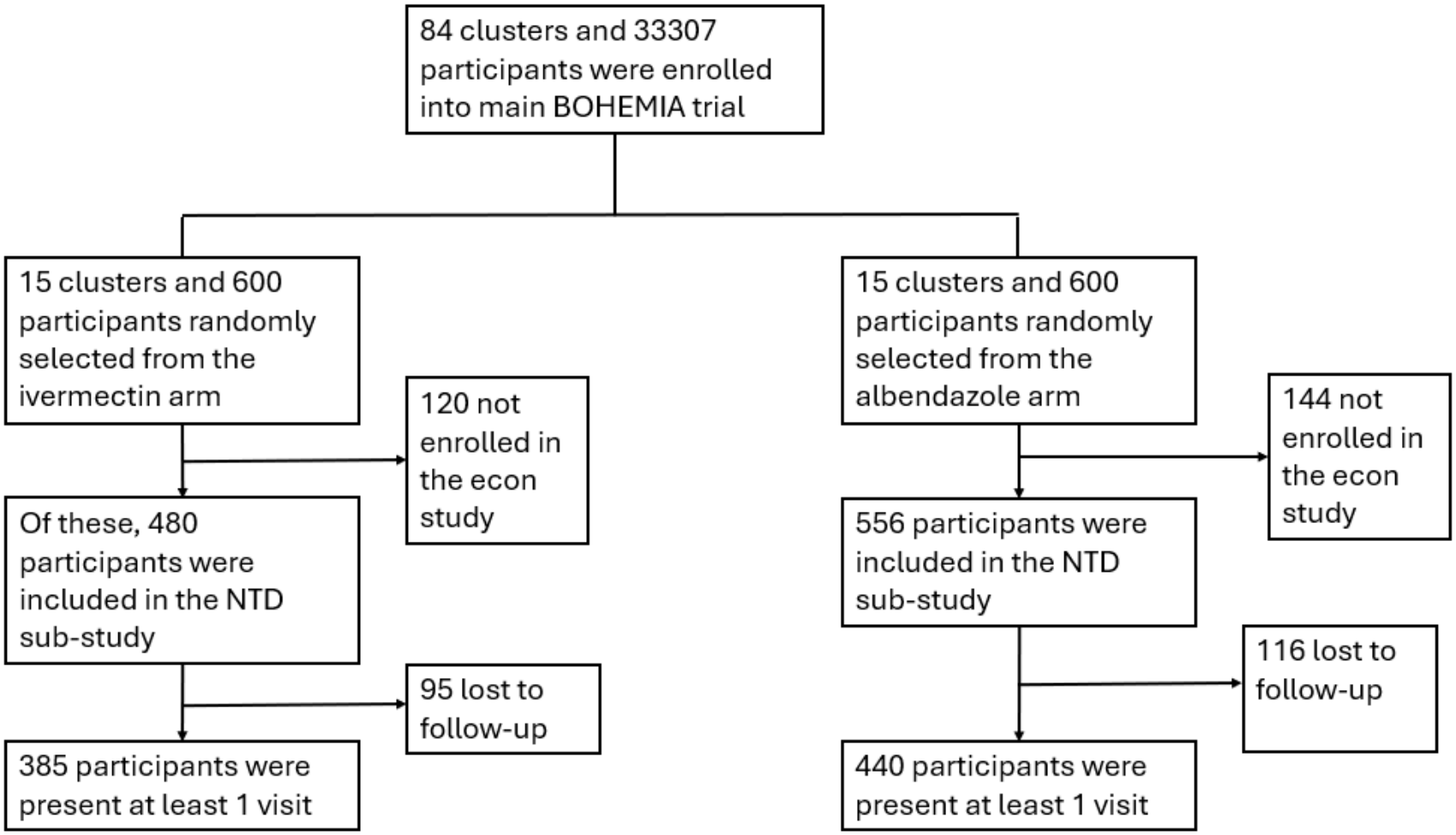
CONSORT flow diagram.

**Table 1.** Sociodemographic characteristics of participants at visit 1 (1 month after the first round of MDA)

|  | Albendazole | Ivermectin |
|---|---|---|
| Number of clusters | 15 | 15 |
| N participants |  |  |
| *1 month* | 440 | 385 |
| *2 months* | 435 | 390 |
| *3 months* | 424 | 390 |
| Sex |  |  |
| Female | 57.0% (251/440) | 53.2% (205/385) |
| Male | 43.0% (189/440) | 46.8% (180/385) |
| Age category |  |  |
| 5–14 | 38.9% (171/440) | 41.3% (159/385) |
| 15–49 | 49.1% (216/440) | 45.2% (174/385) |
| 50+ | 12.0% (53/440) | 13.5% (52/385) |
| Mean treatment coverage | 73.1% | 67.3% |

#### Scabies and head lice

The prevalence of scabies at one month was 0.5% in the albendazole group and 1.0% in the ivermectin group (S3). The prevalence of head lice was 3.3% and 3.9% respectively. No effect of ivermectin MDA was observed at any time point; however, estimates were very imprecise due to sparse data.

#### Tungiasis

At one month post the first ivermectin dose, the prevalence of tungiasis was 7.7% in the albendazole group and 7.0% in the ivermectin group. The prevalence decreased to less than 2% in both study arms at two months and again at three months. There was no statistically significant difference in tungiasis prevalence between treatment arms at any time point (Table 2) (Fig 2).

**Figure 2.**
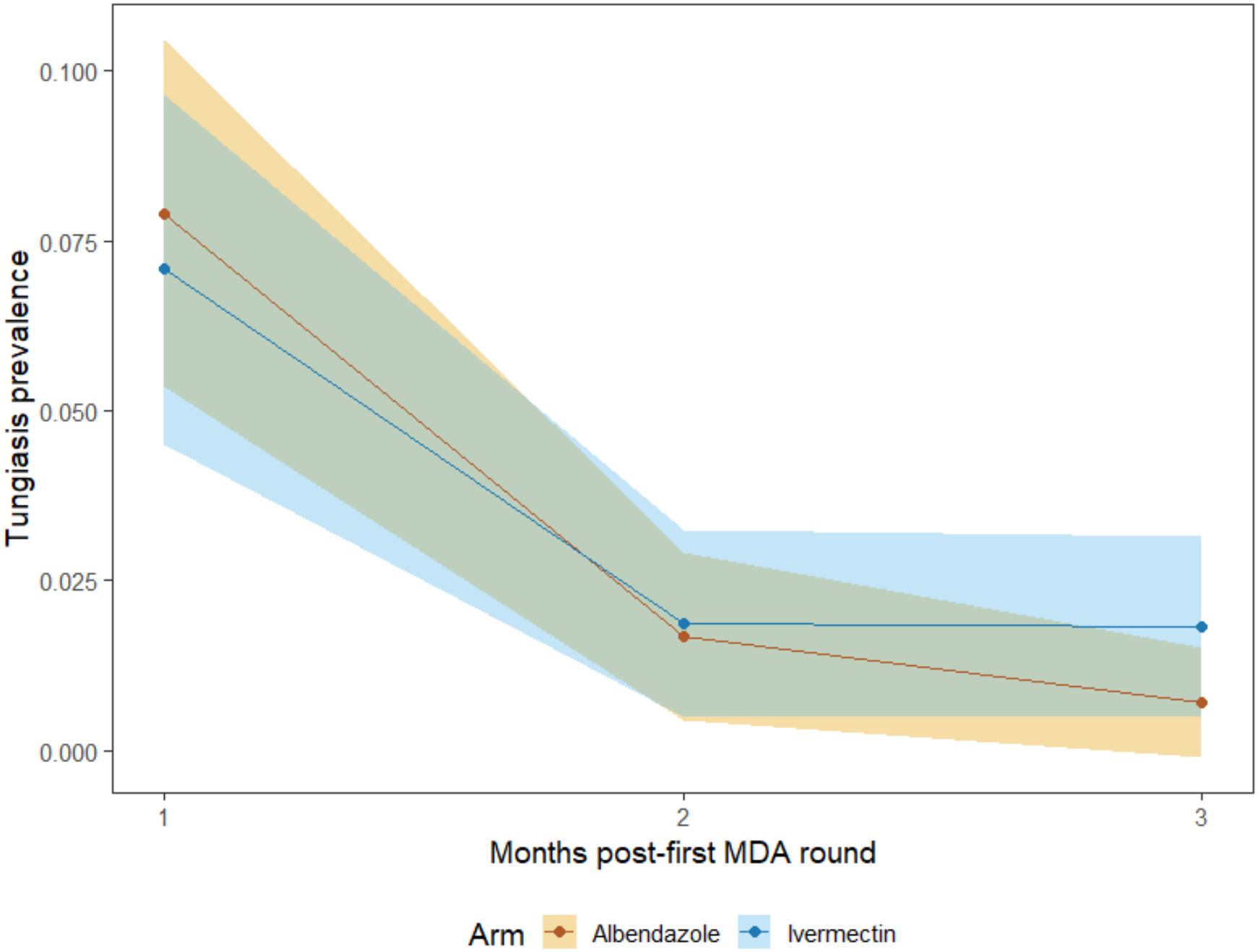
The effect of ivermectin MDA on tungiasis over three months.

**Table 2.** The effect of ivermectin MDA on tungiasis prevalence.

| Treatment | Time post first MDA<sup>a</sup> | n<sup>b</sup>/N<sup>c</sup> | Prevalence %<br>(95% CI<sup>d</sup>) | OR<sup>e</sup><br>(95% CI<sup>d</sup>) | p-value | aOR<sup>f</sup><br>(95% CI<sup>d</sup>) | p-value |
|---|---|---|---|---|---|---|---|
| Albendazole | 1 month | 34/440 | 7.7 (5.2–10.2) | - | - | - | - |
|  | 2 months | 7/435 | 1.6 (0.4-2.8) | - | - | - | - |
|  | 3 months | 3/424 | 0.7 (0-1.5) | - | - | - | - |
| Ivermectin | 1 month | 27/385 | 7.0 (4.5-9.6) | 0.76<br>(0.28-2.07) | 0.60 | 0.65<br>(0.25-1.69) | 0.38 |
|  | 2 months | 7/390 | 1.8 (0.5-3.1) | 0.95<br>(0.26-3.51) | 0.94 | 0.98 (0.26-3.74) | 0.97 |
|  | 3 months | 7/390 | 1.8 (0.5-3.1) | 2.18<br>(0.40-11.79) | 0.37 | 2.26<br>(0.42-12.01) | 0.34 |

<sup>a</sup> mass drug administration, <sup>b</sup> number of cases, <sup>c</sup> number examined, <sup>d</sup> confidence interval, <sup>e</sup> odds ratio, <sup>f</sup>adjusted odds ratio for sex and age

### Clinical features and possible risk factors of tungiasis

Amongst tungiasis cases, 96.9% in the albendazole group and 70% of the ivermectin group were classified as mild (had less than ten embedded fleas) at the one month visit and all cases were mild at the subsequent visits (S4). At the one month visit, the majority of cases had at least one live embedded flea (87.4% of the albendazole group, 66.7% of the ivermectin group, S4), which decreased at subsequent visits in both study groups. Conversely, the majority of cases at the second visit had manipulated lesions (85.7% in the albendazole group, 71.4% in the ivermectin group).

In an exploratory, post-hoc, univariate regression analysis, age group, population density, and mean rainfall were found to be associated with having tungiasis and were included in a multivariate regression analysis (Table 3). In the final multivariate model, only the age group variable retained statistical significance; participants aged between 5-14 had twice the odds of having tungiasis compared to 15-49 year old participants (p<0.01).

**Table 3.**
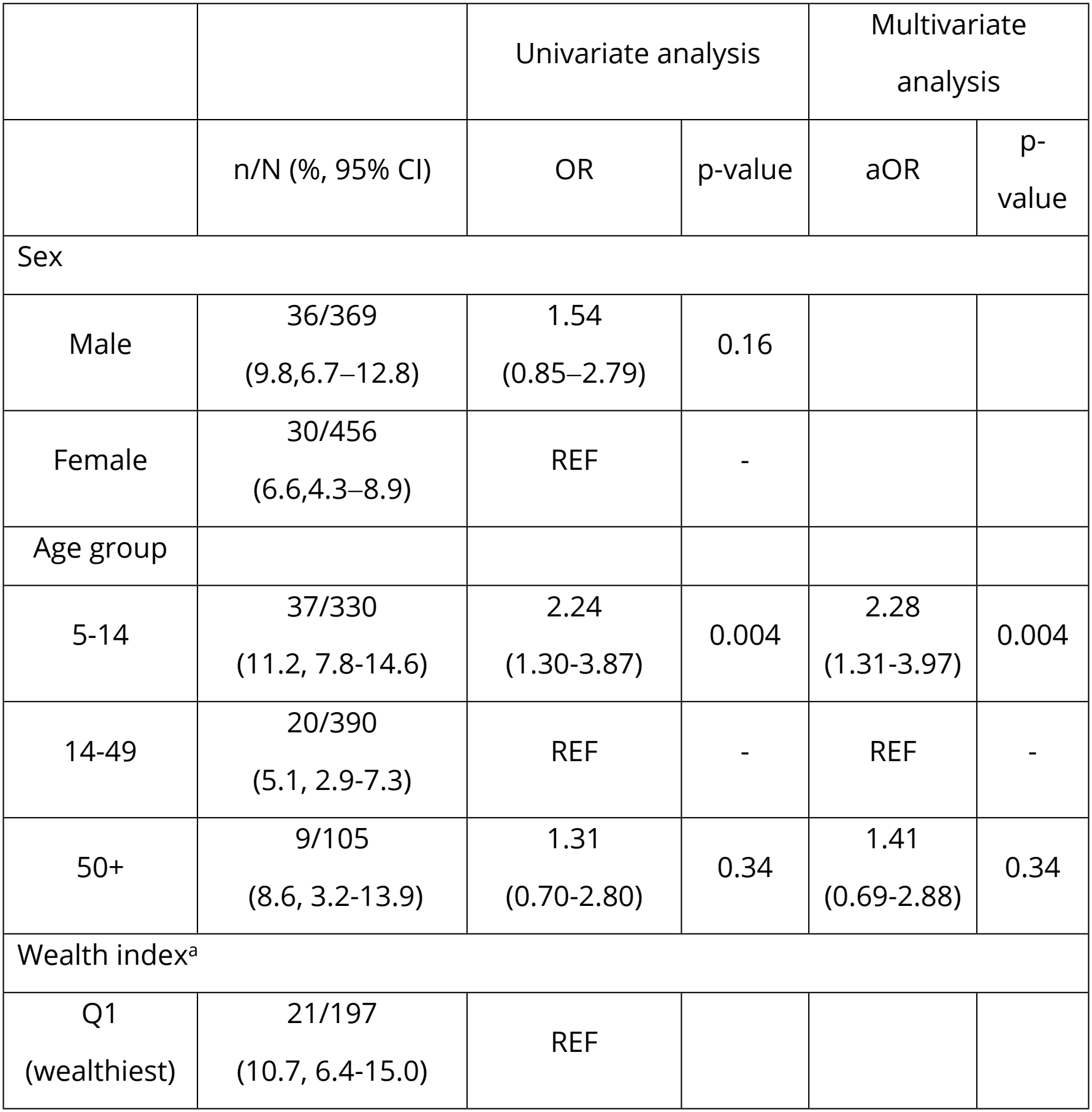
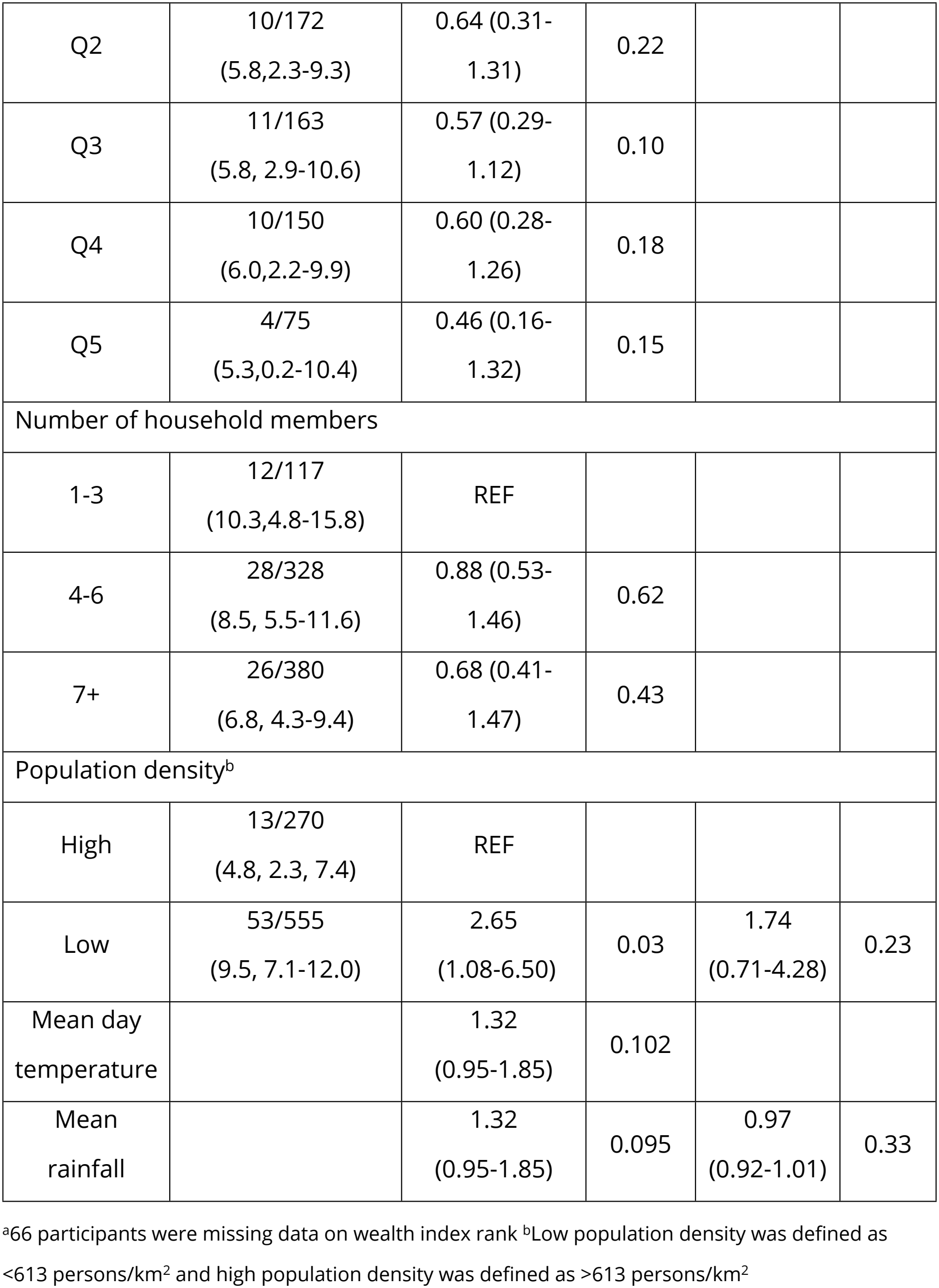
Factors associated with having tungiasis at least once during the study period.

#### Treatment-seeking behaviour and costs associated with tungiasis

One month after the first round of MDA, 10.7% (86/802) participants reported having tungiasis in the past month, and amongst these participants, 24.4% (21/86) reported that they sought treatment, and of those participants, 61.9% (13/21) reported that the treatment they sought was effective (S5). The overall median treatment cost was 0 KSH (Kenyan Shillings). In subsequent visits, there were fewer reports of tungiasis were less frequent, resulting in sparse data.

## Discussion

In this nested sub-study, we aimed to assess the efficacy of ivermectin MDA against tungiasis, scabies and head lice. We observed no statistically significant difference in tungiasis, scabies or head lice prevalence between the albendazole and ivermectin arms at any time point, although our primary outcome estimates were very imprecise due to sparse data. In a post-hoc analysis, we found that being aged between 5-14 was significantly associated with having tungiasis.

Tungiasis prevalence was relatively high at month 1, however, there was a decline in tungiasis during the study period in both arms. It is not clear what caused this decline, however there are several possible explanations. First, it may have been due to natural seasonal variation; there is some evidence indicating that tungiasis is seasonal with peaks in the dry season and declines in the rainy season (30,31). The intervention in this study was targeted during the peak of the short rainy season, and the decline in tungiasis appeared to follow a month of heavy rain (S6). Another possible explanation is that albendazole is efficacious against tungiasis. To our knowledge, albendazole hasn’t been used at scale for tungiasis control or been tested in an experimental setting. However, there are sporadic examples of clinicians using albendazole as treatment for tungiasis with some success (32,33). Finally, it’s possible that being diagnosed with tungiasis led participants to seek alternative (and effective) treatment, which was recommended to participants by the research team. However, when asked about treatment seeking behaviour, less than 30% of participants that reported having tungiasis sought treatment, and this was consistent throughout the study period (S5). A previous tungiasis prevention trial also had a similar finding where tungiasis prevalence and severity decreased significantly in both study and intervention groups, without a clear explanation, but authors postulated a seasonal link or behaviour change among participants (34).

In another study within the BOHEMIA trial, photovoice was used to explore perceptions of the intervention in the community, and participants perceived the intervention to improve symptoms of tungiasis in the ivermectin arm, but not in the albendazole arm (35). Although the effects that may have been perceived by the community are contradictory to the results of this study, the finding suggests that the community values tungiasis control.

Whilst our ability to assess the effect of ivermectin MDA on scabies and head lice in this trial was limited due to low prevalence in both arms, given the scarcity of data in this region, the prevalence data generated from this trial are also valuable. To our knowledge, only one small-scale study assessed scabies prevalence in Kenya between 1993-1999, and one small-scale study on head lice in 1987, each within a single school (36,37). Regarding the efficacy of ivermectin MDA against these diseases, in a study that assessed the efficacy of ivermectin MDA designed for malaria against scabies in The Gambia, no statistically significant effect on scabies was observed (38). In a parallel trial in Mozambique, however, that also assessed ivermectin MDA for malaria, in a region where there was a prevalence of around 10% for both scabies and head lice, and a significant reduction in both diseases, therefore it is likely that in epidemiologically similar regions would also experience a reduction in these infestations (21,22)

There were several limitations to this study. Firstly, the low prevalence of ectoparasitic diseases at 3 months meant that our primary outcome estimates were very imprecise. Secondly, there was a lack of baseline data, which meant that whilst we were able to confirm that the two arms were balanced in terms of age, sex and wealth, without data on the primary outcome, it is not clear whether the two groups were comparable. Finally, the short follow-up period prevented us from fully capturing long-term effects and long-term patterns in tungiasis transmission.

## Conclusions

In this study, we did not observe any effect of ivermectin MDA designed for malaria on tungiasis, head lice or scabies; however, our estimates were very imprecise due to sparse data. Our findings corroborate with other studies showing that children aged between 5-14 are at particularly high risk of tungiasis. Further research on the transmission dynamics of tungiasis is needed and would help policymakers and public health teams to develop effective control strategies.

## Data Availability

All relevant data are within the paper and its Supporting Information files.

## Acknowledgements

We would like to acknowledge the community members for their willingness to participate in this study, and the field team for their time and commitment to this project. We would also like to acknowledge Dr Anna Last who provided feedback on an early draft of this manuscript.

This work was funded and supported by Unitaid under the BOHEMIA grant. ISGlobal acknowledges support from the Spanish Ministry of Science and Innovation through the Centro de Excelencia Severo Ochoa 2019-2023 Program (CEX2018-000806-S), and support from the Generalitat de Catalunya through the CERCA program.

## Author contributions

JFA, CC, and NRR conceived the study. JFA conducted the formal analysis. Investigation was undertaken by JFA, LE, RO, AS, EE, MK, VV, SM, AB, MN, AM, SM, LK, PRC, NRR, JM, and MM. JFA, LE, NRR, MM, and CC developed the methodology. JM, MM, and CC provided supervision. JFA wrote the original draft of the manuscript. All authors contributed to writing, reviewing, and editing the manuscript.

